# Associations between early-life infectious illness and growth in a diverse Northern California-based birth cohort

**DOI:** 10.64898/2026.12.23.26371391

**Authors:** Catherine Ley, William A. Walters, M Luz Sanchez, Thomas D. Haggerty, Natali Aziz, Jenny D. Biller, Ruth E. Ley, Julie Parsonnet

## Abstract

**Background:** Frequent early-life infections have been associated with reduced early childhood growth. Conversely, lack of infection may increase growth. We examined whether maternally-reported infection-like illnesses impacted growth trajectories in a multiethnic birth cohort from the San Francisco Bay Area, California.

**Methodology/Principal Findings:** The Stanford Outcomes Research in Kids (STORK) study followed pregnant mothers then their infants to age 36 months. Mothers reported weekly the number of days their child experienced illness (fever/diarrhea/upper respiratory infection). Weight was measured every four months. Ordinary least squares regression modeling assessed associations between reported illness-days and growth outcomes adjusted for birth weight-for-age Z-score (WAZ), with our primary model examining illness-days in years 1 and 2 (Y12) and mean WAZ in year 3 (meanWAZ).

Of 128 newborns enrolled, 82 (64.1%) were followed into year 3. Mothers reported 28 (median; Q1-Q3:14-63) baby-illness-days over Y12; incidence was greater for English-speakers. Accuracy of report to medical records was higher among educated, predominantly English-speaking vs. less educated mothers (fever concordance: 87.0% vs.71.7%, p=0.01). Fewer illness-days corresponded to greater meanWAZ in our model; interaction between language and illness-days necessitated stratification (model coefficients: illness-days: -0.008 (95%CI:-0.01,-0.004); interaction: 0.022 (95%CI:0.01,0.04)). For English-speaking mothers, increasing Y12 illness-days led to meanWAZ decreases (28 illness-days: -0.20 Z-score) and for Spanish-speaking mothers, increases (0.33-Z-score).

**Conclusions/Significance:** In this resource-rich environment, fewer infection-like illness days were associated with increased early childhood growth - but only in children of English-speaking mothers, likely reflecting differential accuracy of weekly reporting. Healthier early childhood may contribute to increasing weight in US children.

## Introduction

Obesity, a global epidemic [1], has been associated since the 1970s with patterns of increased food intake and reduced exertion [2]. However, obesity was already increasing during the 1930s [3], continuing through World War II and its aftermath. One global factor changing dramatically during this period in rapidly industrializing countries was infectious disease burden [4-6]. Major reductions in infectious diseases have been attributed to increasing standards of living, public health advances (e.g., sanitation, refrigeration, vector control, vaccination), antibiotics, and greater access to medical/dental care [7]. Given that humans have evolved with microorganisms [8], both commensal and pathogenic, increasing obesity might be in part a consequence of the loss of once ubiquitous infectious diseases.

Infection in most biological systems is associated with increased metabolic rate, fever, production of cytokines and immune system stimulation [9]. In humans, each degree centigrade increase in core temperature is associated with a 10-13% increase in metabolic rate (∼100-130 kcal/day)[10]. In the absence of infection, this energy is available for other uses such as, in infants, growth.

Among undernourished children in under-resourced developing countries, childhood growth can be delayed by high infectious disease burden to the point of irreversible weight and height change [11-13]. In resource-rich developed countries, however, this effect of infection on growth is less clear. In two large studies, lower childhood weight was associated with *lower* rates of untreated diagnosed infectious illness, in either the first year of life [14] or later childhood [15]; infections, identified via medical records, were presumably severe enough to warrant a doctor’s visit. Unreported childhood illnesses – those that do not require a doctor’s visit – which are more frequent and presumably milder, have rarely been considered. A single population-based Dutch birth cohort study found that increased infections by annual parental recall were associated with increased obesity in adolescence [16]. To clarify the effect of childhood illness on general growth in a resource-rich region, we established a birth cohort in the San Francisco Bay Area, California, and examined whether, using weekly surveillance, the incidence of maternally-reported infection-like illness during the first years of life was associated with weight-for-age Z-scores (WAZ) in the third year.

## Materials and methods

The Stanford’s Outcomes Research in Kids (STORK) study was approved by Stanford University’s Administrative Panel on Human Subjects in Medical Research and the Santa Clara Valley Medical Center Institutional Review Board (ClinicalTrials.gov ID: NCT01442701).

### Cohort

STORK is a multiethnic cohort of pregnant mothers and babies followed from the second trimester through the child’s third birthday (S1 Fig)[17]. Recruitment occurred at prenatal clinics serving primarily lower income communities or by self-referral (Stanford Health Care, Stanford, CA; Santa Clara Valley Medical Center, San Jose, CA), from 7/2011 to 2/2015. Participants were English- or Spanish-speaking women aged 18–42 years with a singleton pregnancy, no pre-existing diabetes, who provided written informed consent. Babies were enrolled approximately three weeks after birth, and we anticipated a sample size of at least 128 mother-baby pairs based on the expected cumulative incidence of diarrhea. An interviewer-administered enrollment questionnaire ascertained household and maternal characteristics including race (Asian/Black/White/Other), ethnicity (Hispanic/non-Hispanic), country of origin (US-born or not) and years of education (additionally, categorized as high school or less (HSL) or more than high school (MHS)). Weekly surveys in English or Spanish, administered by telephone or email as preferred by the mother, assessed for the prior week both types and days of infection-like illness symptoms in sick babies and a similar number of health-related questions in healthy babies.

The first household visit for the enrolled mother-baby pair occurred when the baby was aged approximately two months and households were visited every four months thereafter. Babies were weighed in pounds using a calibrated scale; if unable to sit or stand, the child was weighed in the mother’s arms.

Although mothers consented to review of their baby’s pediatricians’ records, not all were provided by clinicians; additionally, records from pharmacies, emergency rooms and urgent care facilities were often unavailable. Birthweights and acute illness visits found in medical records were abstracted. Chart data were recorded in Medrio (San Francisco, CA). All other information was managed in REDCap [18].

### Statistical analysis

The STORK cohort’s primary objective was to assess the association between infectious disease (measured in reported illness-days) and growth (as measures of WAZ).

Illness-days during the prior week were defined as the number of reported days with fever, diarrhea or upper respiratory infection (URI; cough, cold, and/or ear-tugging); overlapping illnesses on any given day counted as a single illness-day. “Overall” illness duration was defined as the total number of reported days of any illness over the time period of interest (illness in: year 1 only: Y1; years 1 and 2 combined: Y12; years 1-3 combined: Y13). Illness episodes were not defined since symptom start/end dates were not collected. Using clinical records when available, infectious illness-like clinical diagnoses were categorized as overall (infection), or as fever, diarrhea or URI, as appropriate. A reported day of a specific illness corroborated a clinical diagnosis if the report occurred within +/-14 days of the clinical visit.

Weight values measured before 1,125 days (age ∼36 months) were converted to age- and sex-specific WAZ values [19]. Two physicians reviewed all weight values; none were excluded from analysis. Our primary *a priori* weight-related outcome was mean WAZ in year 3 (meanWAZ).

Secondary outcomes included the change in WAZ between each child’s birthweight and weight at their third birthday (deltaWAZ), mean WAZ in years 2 and 3 combined (Y23meanWAZ) and, *a posteriori*, WAZ at the third birthday only (Y3WAZ). Our primary independent illness variable was number of illness-days in Y12. Secondary analyses considered number of illness-days in Y1 or in Y13. Potential confounders specified *a priori* based on known or plausible associations with either illness-days or WAZ variables included both demographic and household characteristics (see Table 1). Statistical comparisons used linear regression, Chi square, Fisher’s Exact, Kruskal-Wallis, Student’s t- or Wilcoxon tests, as appropriate.

**Table 1:**
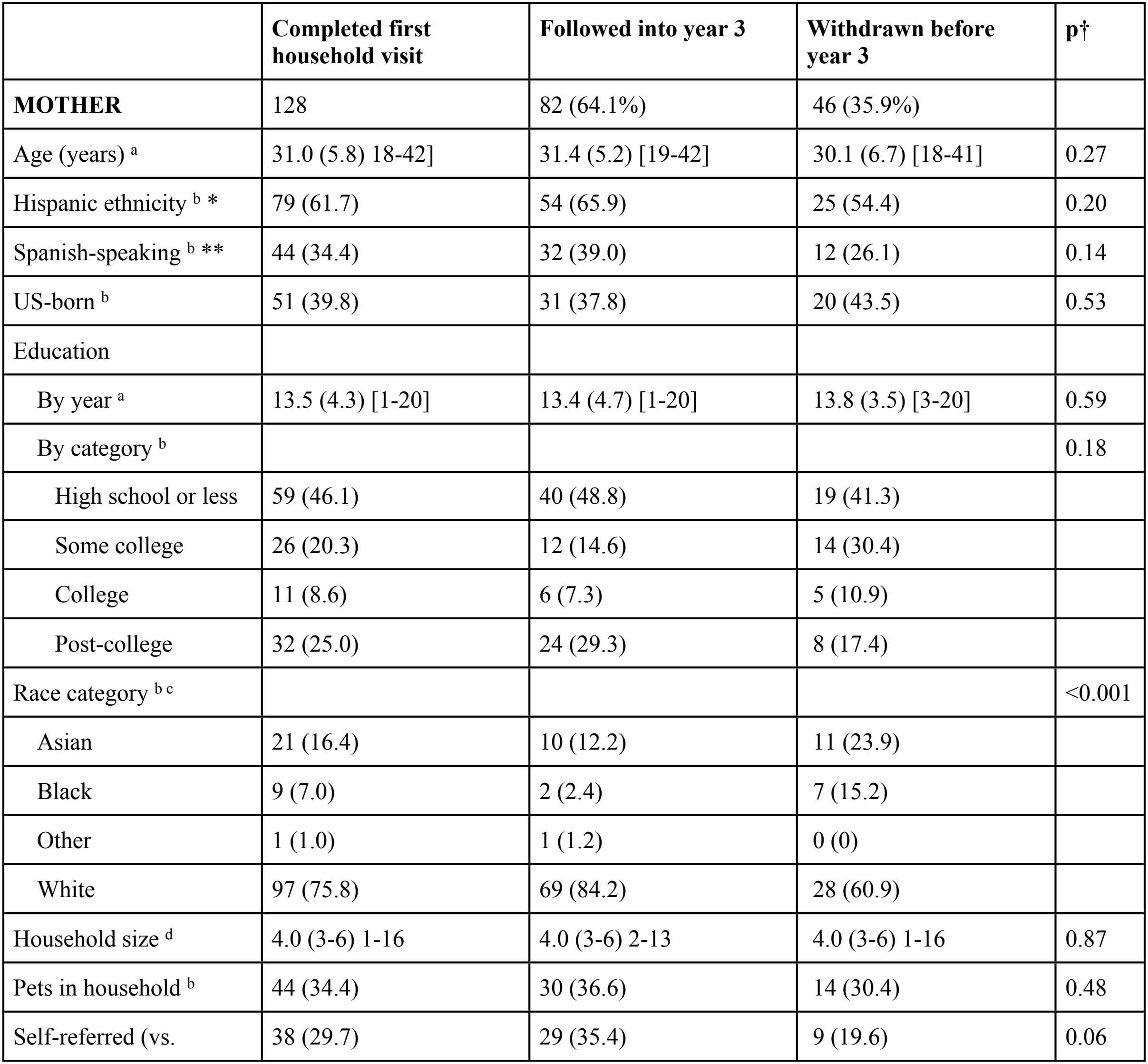
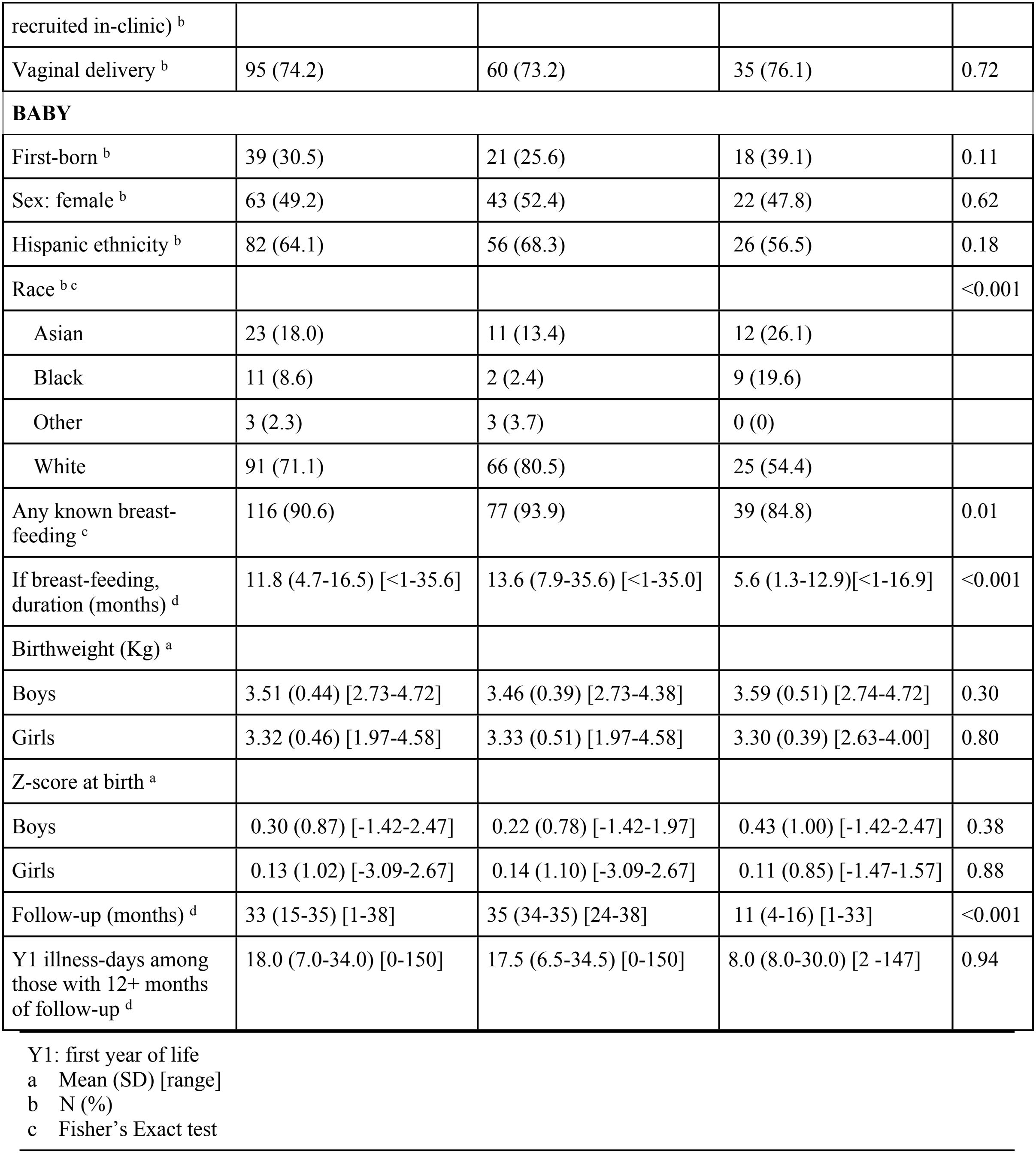
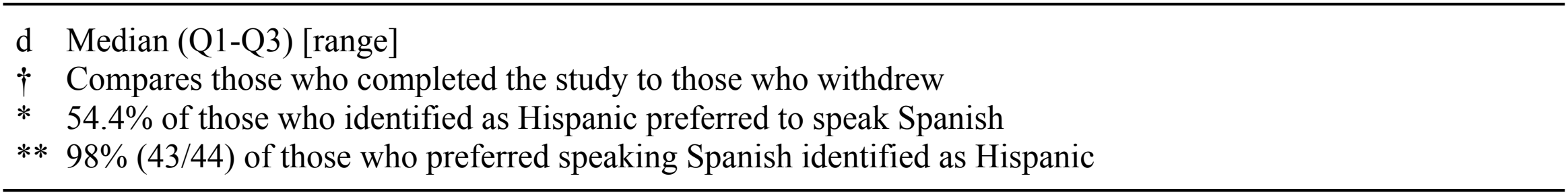
Characteristics of mothers and their babies at baseline overall, among those who were followed into the baby’s third year and among those who withdrew before year 3.

Multiple ordinary least squares (OLS) regression models were used to examine the relationship between illness-day measures (X) and weight-related outcomes (Y) including potential confounders (Z), specified as Y= β0 + β1X + β2Z + ɛ. The β1 coefficient provides the estimated change in the weight-related outcome for a one unit-change in the illness-days measure, bounded by 95% confidence intervals (CI). OLS model assumptions were assessed through visual inspection of Q-Q and residual plots. Each model’s goodness-of-fit was evaluated using the coefficient of determination (R^2^). A threshold of p≤0.05 determined statistical significance.

Model interaction terms between illness-days and each potential demographic/household confounder were evaluated separately. Interaction terms with p<0.1 were deemed statistically significant; simple regression models were then rerun stratified according to each level of the effect modifier.

Models were run including WAZ at birth (birthWAZ) as an additional confounder. Adjustment for multiple comparisons was not performed. SAS version 9.4 (SAS Institute Inc., Cary, NC) was used for descriptive/bivariate analyses (CL) and R version 3.4.0 was used for WAZ derivation and regression modeling (*zscorer*, *lm*, and cor.test(method=Spearman)) (WW), reflecting each analyst’s software of expertise. Data and link to analysis details are available at the Stanford Digital Repository [20].

## Results

### Sample

The STORK cohort enrolled 147 mother-baby pairs at birth, of which 128 (87.1%) completed a first household visit at age ∼2 months, 82 (64.1%) were followed into their third year and 78 (53.1%) completed a ninth household visit at ∼age 3 years (Fig 1). Primary reasons for withdrawal included loss to follow-up (35 families) and moving out of the Bay Area (16 families). Babies who completed the initial household visit were followed for a median of 33 months (Q1-Q3:15-35) from 12/2011 to 7/2019.

**Fig 1.**
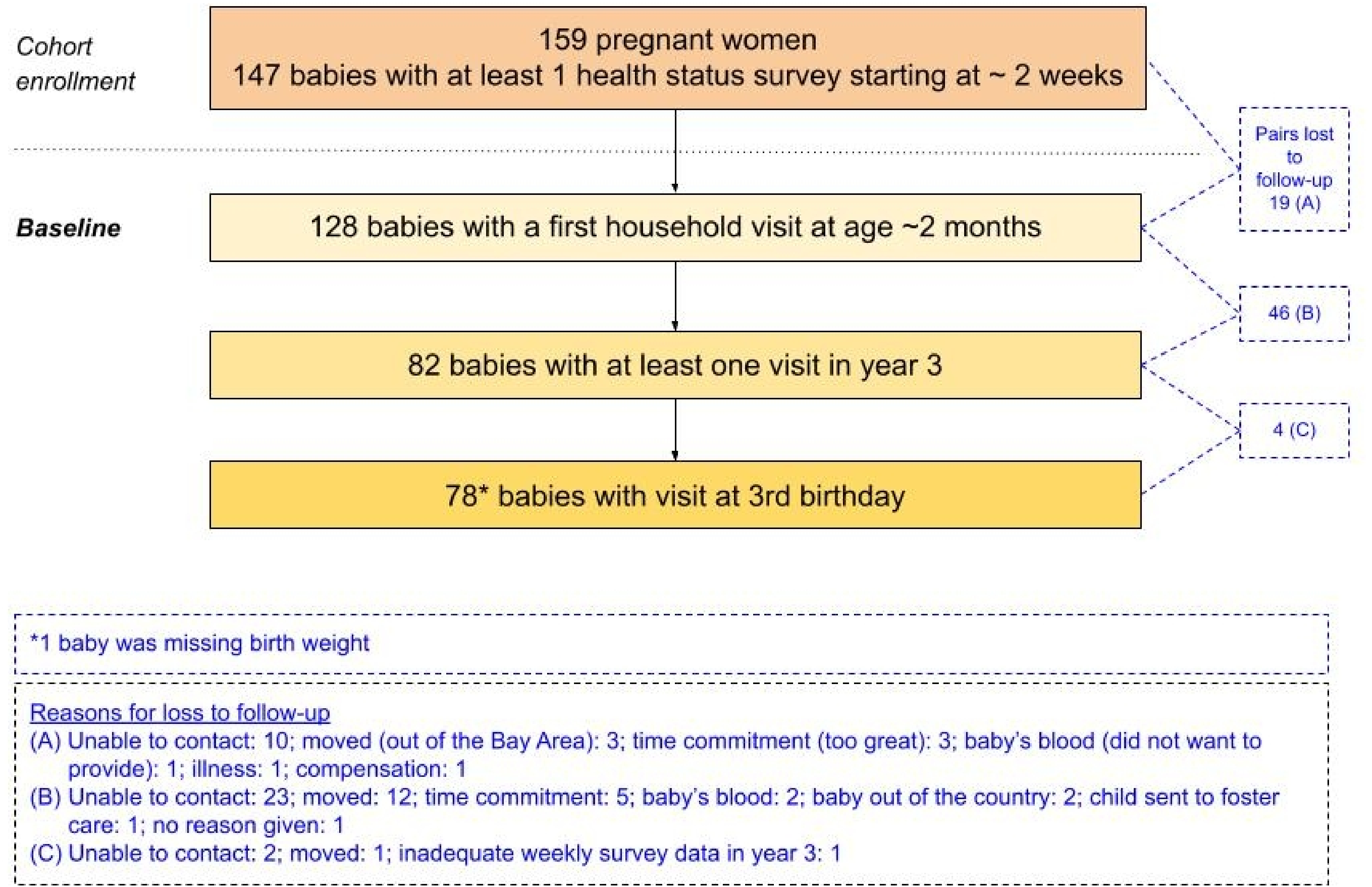
Sample size flow chart.

Almost two thirds (61.7%) of enrolled mothers identified as Hispanic; of these, 54.4% preferred speaking Spanish, only one of whom was US-born (Table 1). Education levels were statistically significantly different between Spanish-speaking and English-speaking mothers (median: 9.0 (Q1-Q3: 8.5-12) vs. 15.0 (13.0-18.0) years, p<0.001), with most English-speaking mothers completing high school or equivalent (English-speaking: 76.2%, Spanish-speaking: 11.4%, p<0.001). Most babies (97.5%) received at least some breast milk with similar breast-feeding duration between Hispanic and non-Hispanic mothers (median: 12.2 vs. 11.3 months, respectively; p=0.84).

Mothers of babies who participated through the third year of follow-up were similar to those who were lost-to-follow-up with respect to ethnicity, preferred language, being US-born, education level and birth weight. Mothers whose babies completed follow-up, however, were more likely to identify as White or provide breast milk for a longer time than those who did not complete the study (Table 1).

Over the baby’s first year, mothers reported a median of 16 illness-days, primarily URI (reported in 113 babies) followed by fever (98 babies) and diarrhea (67 babies) (Table 2; S2 Fig). Reported illness-days were greater in English-speaking or US-born mothers than in Spanish-speaking or non-US-born mothers (medians: English vs. Spanish: 21 vs. 11.5 days, p=0.01; US-born vs. not: 25 vs. 11.5 days, p<0.01) and increased with maternal education (per year increase: β=2.28 illness-days, p<0.01).

**Table 2:** Days of maternally reported infection-like illness (any and by type) and the association of illness-days in years 1 and 2 with mean WAZ in year 3 (meanWAZ)**.

|  | **Any illness †** |  |  | **Fever** |  |  | **Diarrhea** |  |  | **URI** |  |  |
|---|---|---|---|---|---|---|---|---|---|---|---|---|
| **Illness-days** |  |  |  |  |  |  |  |  |  |  |  |  |
| In year 1 †† | 16 (6-32)<br>[0-150] |  |  | 3 (1-6)<br>[0-28] |  |  | 1 (0-4)<br>[0-36] |  |  | 16 (5-28)<br>[0-149] |  |  |
| In years 1 and 2 combined | 28 (14-63)<br>[1-234] |  |  | 7 (2-14)<br>[0-49] |  |  | 3 (1-7)<br>[0-58] |  |  | 25 (12-159)<br>[0-227] |  |  |
| In years 1, 2 and 3 combined | 60 (32-105)<br>[1-319] |  |  | 12 (5-21)<br>[0-69] |  |  | 5 (1-12)<br>[0-67] |  |  | 53 (27-98)<br>[0-303] |  |  |
| **Models** | **β (p)** | **95%CI** | **R<sup>2</sup>** | **β (p)** | **95%CI** | **R<sup>2</sup>** | **β (p)** | **95%CI** | **R<sup>2</sup>** | **β (p)** | **95%CI** | **R<sup>2</sup>** |
| Adjusted for birthWAZ only<sup>a</sup> | -0.003 | -0.01-0.001 | 0.04 | -0.011 | -0.04 - 0.02 | 0.02 | -0.006 | -0.03 - 0.02 | 0.02 | -0.003 | -0.01 - 0.002 | 0.04 |
| Including interaction term: language x illness days<sup>b</sup> |  |  |  |  |  |  |  |  |  |  |  |  |
| Illness-days | -0.008* | -0.01 - -0.004 | 0.22 | -0.032* | -0.06 – -0.001 | 0.09 | -0.020 | -0.04 – 0.004 | 0.10 | -0.008* | -0.01--0.003 | 0.21 |
| Interaction term | 0.022* | 0.01 - 0.04 |  | -0.032 | -0.003 – 0.10 |  | 0.07 | 0.01 – 0.13 |  | 0.02* | 0.10 – 0.04 |  |
| Stratification<sup>c</sup> by language |  |  |  |  |  |  |  |  |  |  |  |  |
| English<sup>a</sup> | -0.008* | -0.01--0.003 | 0.15 | -0.031 | -0.06 – 0.001 | 0.04 | -0.019 | -0.05 - 0.007 | 0.01 | -0.008* | -0.01--0.003 | 0.13 |
| Spanish<sup>a</sup> | 0.012* | 0.001-0.02 | 0.31 | 0.011 | -0.03 – 0.05 | 0.20 | 0.036 | -0.01 - 0.09 | 0.25 | 0.014* | 0.002-0.03 | 0.33 |

BirhtWAZ/BWAZ: Birth weight-for-age Z-score; meanWAZ: mean weight-for-age Z-score in year 3; Q1,Q3: 25<sup>th</sup>, 75<sup>th</sup> percentiles
† Median (Q1-Q3) [range]
† † Any infection-like illness: reported fever and/or diarrhea and/or upper respiratory infection (URI)
a: Model: f(meanWAZ) = β0 +βX + βBWAZ + ϵ
b: Model: f(meanWAZ) = β0 +βX + βBWAZ + ϵ + interaction term.
c: Within the specified group only.
β (p) Linear model slope estimate and associated 95% confidence intervals. Beta represents the change in expected WAZ measure for each illness-day. For example, every 10 days of any illness in babies of English-speaking mothers decreases the mean WAZ in year 3 (mean WAZ) by 0.08 Z-score.
R<sup>2</sup> Adjusted coefficient of determination
\* p≤0.05
\*\* Overall distribution of meanWAZ: median: 0.211 (Q1-Q3: -0.58-1.08) [range: -2.47-5.17]

Due to statistically significant interaction terms in initial models adjusted for birthWAZ with 82 babies, our final model was stratified by preferred language (English, Spanish). Model results (β, p, 95% CI and R^2^) in each stratum are from simple linear regression.

Reported illness-days in year 2 were higher among English compared to Spanish speakers (medians: overall: 37 vs. 20 days), those with higher maternal education (per year increase: overall: β=5.66 days), and those US-born (overall: 51 vs. 22 days, p<0.01). For babies followed to their second and third birthdays, mothers reported a median of 28 and 60 illness-days, respectively, (Table 2, S2 Fig) and, again, illness-days were associated only with preferred language and maternal education.

Among the subset of babies followed to their third birthday with available medical records (N=64), the median number of infectious illness-visits per baby was 10 (Q1-Q3:5-13) (S1 Table). Distributions of visits were similar among English- and Spanish-speaking mothers and among mothers with more or less education for overall illness, fever and URI; visits for diarrhea were more common among babies of mothers with less education (median visits: 4 vs. 2, p=0.04). More than 70% of clinical diagnoses were corroborated by maternal reports, with the highest corroboration found for fever (79.1%) (S2 Table). For mothers with more education, clinical diagnoses were closely matched with maternal reports (URI: 80.1%, fever: 87.0%); for mothers with less education, matching for URI and fever were 58.7% and 71.7%, respectively.

All babies were born at gestational week 37 or greater. Mean birthweight was 3.42 Kg (Table 1), and was not different by preferred language, education level or ethnicity (p=0.99, p=0.41 and p=0.23, respectively). From age 12 months to 36 months, babies tended to remain on their individual WAZ growth curve with few exceptions (R^2^=0.86) (S3 Fig). Median meanWAZ in year 3 was 0.21 Z-score (Q1-Q3: -0.6-1.1, range: -2.5-5.2) (Table 2) with 7 (9.0%) and 2 (2.6%) above and below the 95th and 5th percentiles for weight, respectively. Median deltaWAZ was 0.28 Z score (Q1-Q3: -0.6-1.1, range: -2.1-4.4). Neither meanWAZ nor deltaWAZ were associated with preferred language (meanWAZ: p=0.30; deltaWAZ: p=0.75) or with years of maternal education (per year: meanWAZ: β=-0.0003, p=0.30; deltaWAZ: β=-0.031, p=0.75).

### Illness vs. weight

Regression models used data from babies with sufficient information on both illness and either meanWAZ (N=82) or deltaWAZ (N=77), respectively (Fig 1). Our initial models, all adjusted for birthWAZ, confirmed only four demographic/household confounders (preferred language, highest maternal education level, ethnicity and being US-born). Given that these variables were highly linked with each other, only one could be included in each subsequent model; we selected preferred language for our primary model because we felt it was the best indicator of acculturation [21].

In our primary model, which included birthWAZ and preferred language as potential confounders, illness-days in Y12 were inversely associated with meanWAZ. We identified a statistically significant interaction between preferred language and illness-days (slope for: illness-days: -0.008 (95%CI:-0.01,-0.004); interaction term: 0.022 (95%CI:0.01,0.04)) (Table 2). We subsequently stratified our model by preferred language. As the number of illness-days increased, babies of English-speaking mothers (N=51) showed less growth overall (change per illness-day in meanWAZ: -0.008 Z-score (95%CI: -0.01--0.003)) (Figure 2, Table 2, S3 Table). For example, a baby’s change in meanWAZ after 28 days of illness (the median illness-days reported in Y12) was approximately -0.20 Z-score for English-speaking mothers. All models by illness subtype (e.g., fever, etc.) showed decreased growth, indicated by negative slope value. In contrast, among babies of Spanish-speaking mothers (N=31), increasing illness-days were associated with increased growth in all models (change per illness-day in meanWAZ: 0.012 Z-score (95%CI:-0.001-0.02); change in meanWAZ after 28 illness-days: 0.33 Z-score) (Fig 2, Table 2, Table S3). Findings were quite similar when education level was substituted for preferred language (S4 Fig, S3 Table).

**Fig 2.**
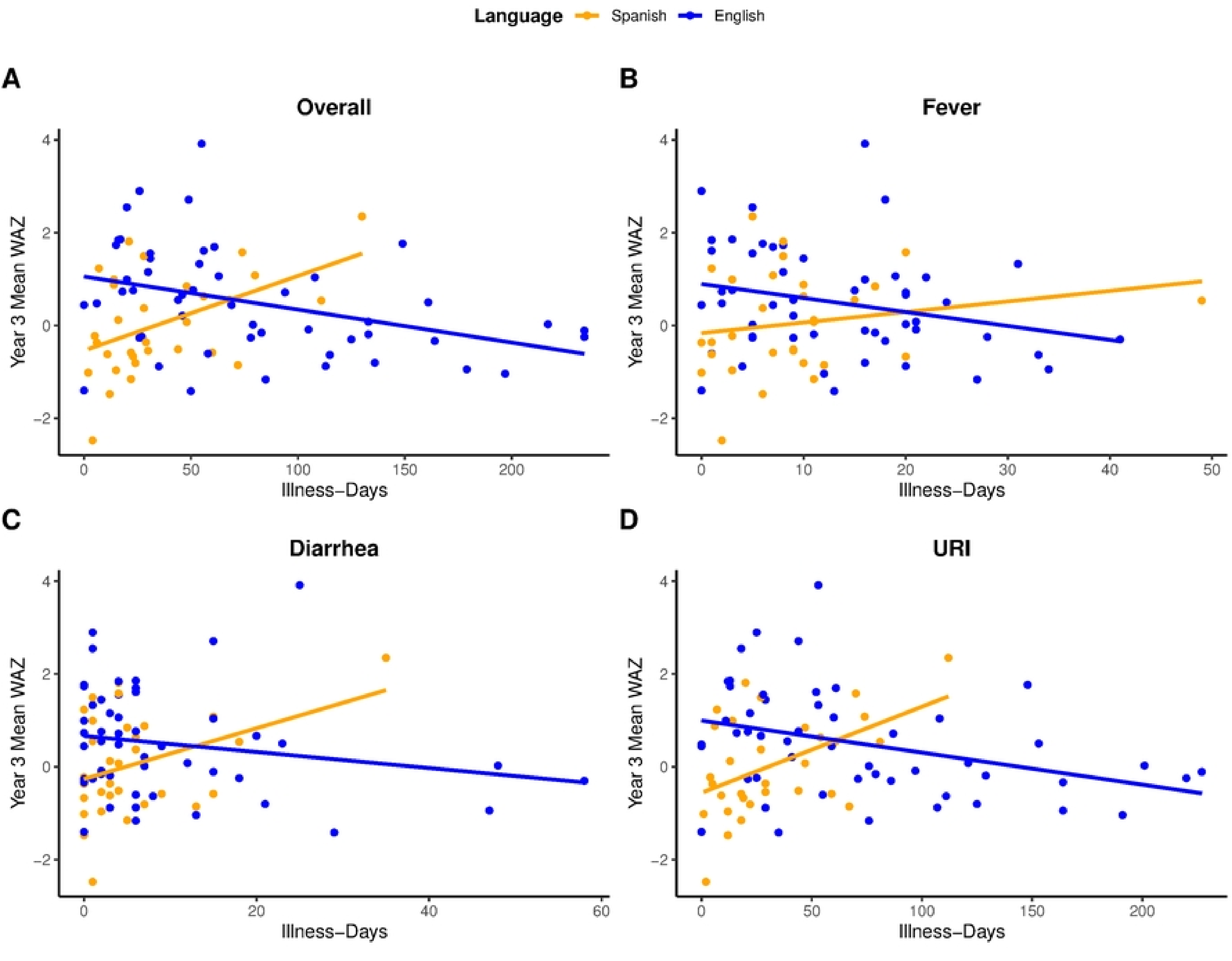

Patterns similar to the above were observed when considering illness days over the full three years and both change in growth from birth to the third birthday (deltaWAZ) and WAZ at the third birthday (Y3WAZ) (S5 Fig, S6 Fig, S3 Table). Language remained a statistically significant effect modifier with stratified models again showing decreased growth among babies of English-speaking mothers and increased growth among babies of Spanish-speaking mothers (S3 Table). Stratification by education again yielded similar results.

Models examining the associations of illness-days in year 1 only and mean WAZ across years 2 and 3 showed a trend towards decreased growth (i.e., negative slope estimates) among babies of English-speaking mothers and increased growth (i.e., positive slope estimates) among babies of Spanish-speaking mothers, although statistical significance at p≤0.05 was not met in almost all cases (S7 Fig, S3 Table).

Across all models, illness-days explained up to 39% of the variation in WAZ measures (R^2^ range=0.02-0.39).

No associations were observed between number of physician-reported infectious diseases diagnoses overall and either meanWAZ or deltaWAZ in the subset of babies with medical records (data not shown).

## Discussion

In a Northern California birth cohort, fewer maternally-reported infection-like illness-days collected via weekly surveillance over the first two years of life were associated with greater increases in WAZ in the third year of life – but not among all babies. This finding for illness-days both overall and by subtype was observed in babies of English-speaking but not of Spanish-speaking mothers. Our results suggest that the frequency of childhood illness in resource-rich countries may indeed modify infant growth in at least some sub-populations.

Physiologic responses to infectious illness - fever, increased metabolic rate, inflammation, fatigue, decreased appetite - have high caloric costs, especially over many days. A normal response to this caloric deficit in children in the short term is weight loss followed by growth after infection resolution [22]. Illustrating the complexity of using exposure and outcome measures which are simultaneously changing over the same timeframe, children who are not gaining weight or who are gaining excessive weight may be at increased risk of subsequent infection in the longer term [23-28]. To minimize this effect, our primary model evaluated the temporal sequence of cumulative illness in the first 2 years affecting longer-term lagged growth in year 3.

Weekly illness surveillance was central to this study, and reported illness rates were higher among mothers preferring English or with more years of education than among those preferring Spanish or with a high school education or less. Preferred language and education level were tightly linked factors with overlapping participants. It is possible that mothers preferring Spanish under-reported mild illnesses, rather than families of mothers preferring English actually incurred more illness. Previously, we found that illness reports during the first year of life by mothers with lower levels of education were poorly associated with medical records, whereas reports from those with higher levels associated better [29]; we confirmed this finding using data over the first three years, where corroboration particularly of fever was high among mothers with some college education (87.0%). Biased reporting with less English fluency or less education has been shown in other studies [30,31]. Language spoken at home is one of the strongest demographic markers of acculturation [21]. Although STORK included a test of comprehension of study requirements at the time of enrollment, it remains possible that mothers who did not speak English had either language barriers or cultural views that altered reporting. It is also possible that mothers preferring English overreported minor illnesses; such overreporting, however, would likely underestimate any effect of illness on growth. Symptom diaries completed prospectively are challenging to complete [32], and for a 3-year-long study, a weekly health survey may be too frequent for high compliance. Optimal methods and survey collection frequency to accurately describe an individual’s health status over the longer term will require different incentives according to both the population under study and the study timeframe.

We did not anticipate that stratification by language would lead to statistically significant opposing effects, with increased illness days statistically significantly associated with increased growth in many instances among Spanish-speaking or less educated mothers. In our study, Spanish-speaking mothers or those with at most a high school education identified primarily as Hispanic and were non-US born. The American Academy of Pediatrics (AAP) recommendations include exclusive breastfeeding until approximately six months of age when solid foods are introduced [33]; Hispanic mothers, however, have shown a cultural preference for non-exclusive breast-feeding and early solid food introduction and for heavier babies, perceived as healthier.

These behaviors along with the influence of extended family are associated with infant overfeeding [34,35]. No published studies to date, however, suggest that illnesses among babies of Hispanic mothers are associated with increased feeding. A mildly ill child who is behaving normally may not be recognized as unwell [36], particularly in the absence of pediatric health information due to language barriers or poor health care access. Alternatively, a higher tendency towards socially desirable or agreeable responses has been shown among Hispanic study participants [37]; it may be that in a study of generally healthy babies such as in STORK, some mothers might identify their mildly ill babies as healthy.

While our design did not focus on clinical diagnoses by physicians, clinical illnesses were highly corroborated by maternal reports among babies with medical records, and in this group no effect was observed between first year clinical diagnoses and growth. This finding runs counter to the reported positive associations between first year infectious diagnoses and increased growth in the US [14,15]. The majority of infection-like illnesses occurring in generally healthy children, however, do not come to medical attention [38-42]. Inclusion of mild illnesses, particularly low fever and likely primarily of viral etiology [43], identified only via weekly surveillance may cumulatively have a substantial effect not observed when considering only illnesses severe enough to warrant medical attention and possible antibiotic use. Collection of mild or moderate symptoms over long timeframes, though, remains problematic. While annual parental recall is likely fairly accurate for severe illness [44], it is far less so for mild conditions [45,46], necessitating a more frequent symptom collection method. The accrual of a large sample of parent-baby pairs reporting non-clinically relevant symptoms to verify our finding will be complicated but important.

Beyond potential illness reporting differences between subgroups, several limitations to this study should be noted. First, we were missing consistent length/height measures, which would have allowed us to identify over- or underweight (weight-for-length measures) children over time. Height measurement was challenging in many home situations and often inaccurate at physician visits. Excessive weight gain in infancy, however, has been associated with persistently elevated weight and later obesity [47] and, using weight only, we identified more children above the 95th percentile for weight at 36 months than below the 5th percentile (9% vs. 3%). Second, as expected, we had loss-to-follow-up of these young families over three years, with over a quarter of those who provided a reason for withdrawal moving away from the Bay Area. Baseline characteristics of those who did and did not complete the study, however, were similar for all characteristics other than for race category and breast feeding, with those who participated for three years more likely to be White than non-White. It is unclear how selection bias due to race and breast-milk use, independently from preferred language, education and ethnicity, may have affected the relationship between illness and growth. Third, we were limited by our lack of access to complete medical records and could not validate all non-mild illness reports. Many families utilized a wide range of medical care options - urgent care, pharmacies and emergency rooms - restricting our access to medically diagnosed and presumably more severe illness reports. Fourth, growth in babies is clearly multifactorial, with illness-days but one potential predictor - in this study though, illness-days explained up to a third of growth variation among babies, warranting further investigation.

Finally, given our small sample size and the large number of statistical comparisons, none of our findings would remain had we applied a Bonferroni correction. However, despite an expected false-positive rate of approximately 5%, the high reporting accuracy within a subgroup of mothers supports the presence of a consistent signal.

In conclusion, as in developing countries, increasing days of childhood infection-like illnesses in this resource-rich region were associated with decreasing weight measures over time, whereas fewer days of illness corresponded to increasing weight measures. In our study, these associations occurred only among babies of mothers who were English-speaking or with more than a high school education. Whether these weight changes are maintained past the age of 36 months remains to be explored. Meanwhile, this study provides a novel perspective on how mild illnesses may affect childhood growth over time.

## Data Availability

The minimal data set is available at the Stanford Digital Repository at https://doi.org/10.25740/wp542hm7459

## Acknowledgments

We are grateful to the STORK families for their willingness both to participate in a 3-year longitudinal research study on a weekly basis with their newborn infant and to accept our presence in their lives. We wish to thank all the field research personnel including summer interns who helped establish and maintain the STORK cohort over the years. Finally, two anonymous reviewers provided invaluable feedback, for which we are extremely appreciative.

## Supporting information

**S1 Fig:**
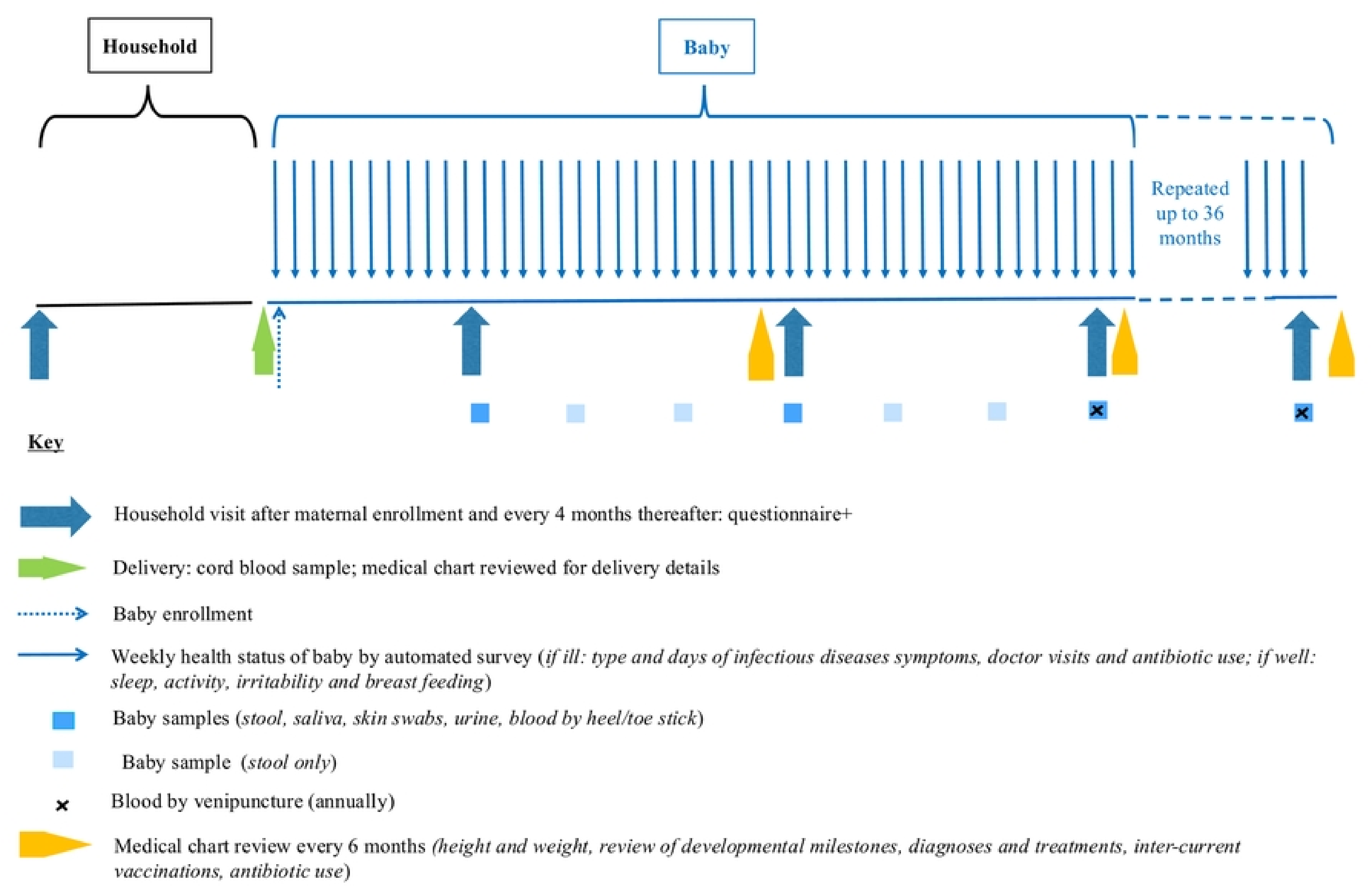
Schedule of assessments.

**S2 Fig:**
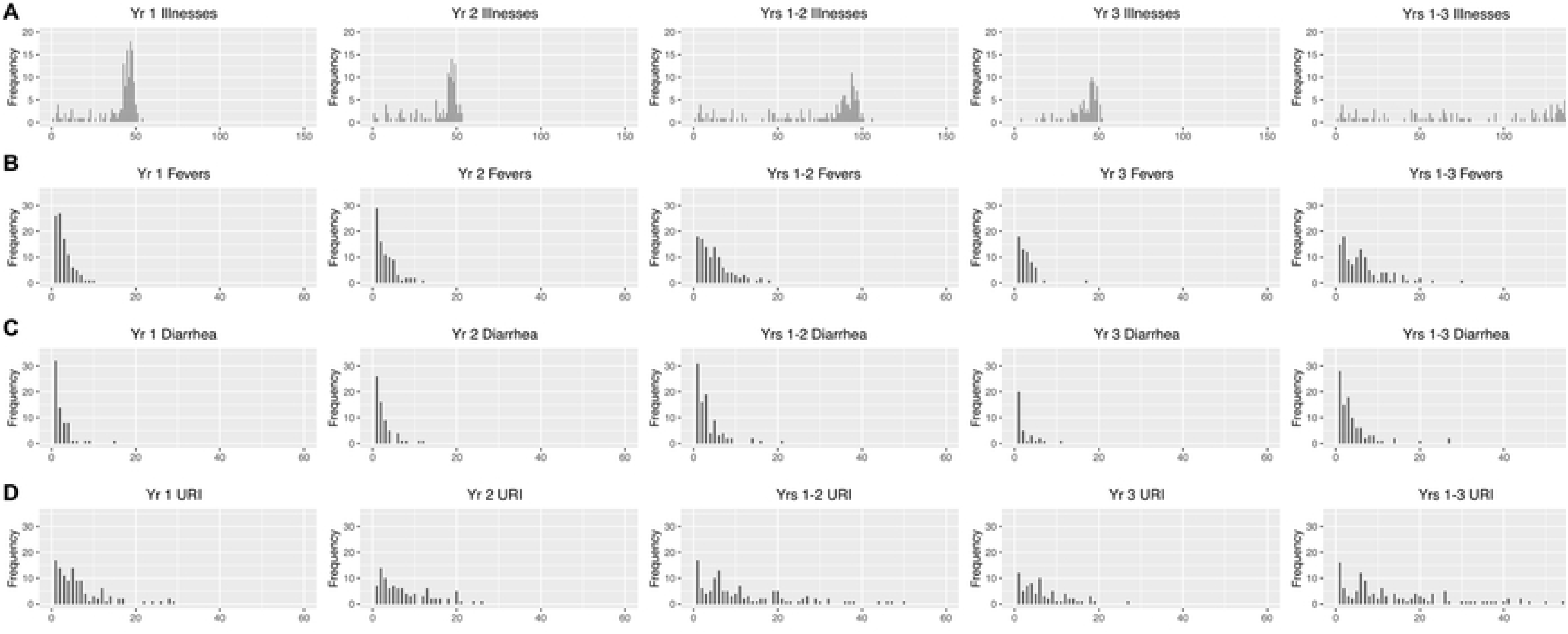
Distribution of days of maternally reported infection-like illness overall and by type, by year of life and in combination. Days of maternally reported illness for year 1, year 2, years 1 and 2 combined, year 3, and years 1-3 combined: (A) illness overall, (B) fever, (C) diarrhea, (D) upper respiratory infection (URI).

**S3 Fig:**
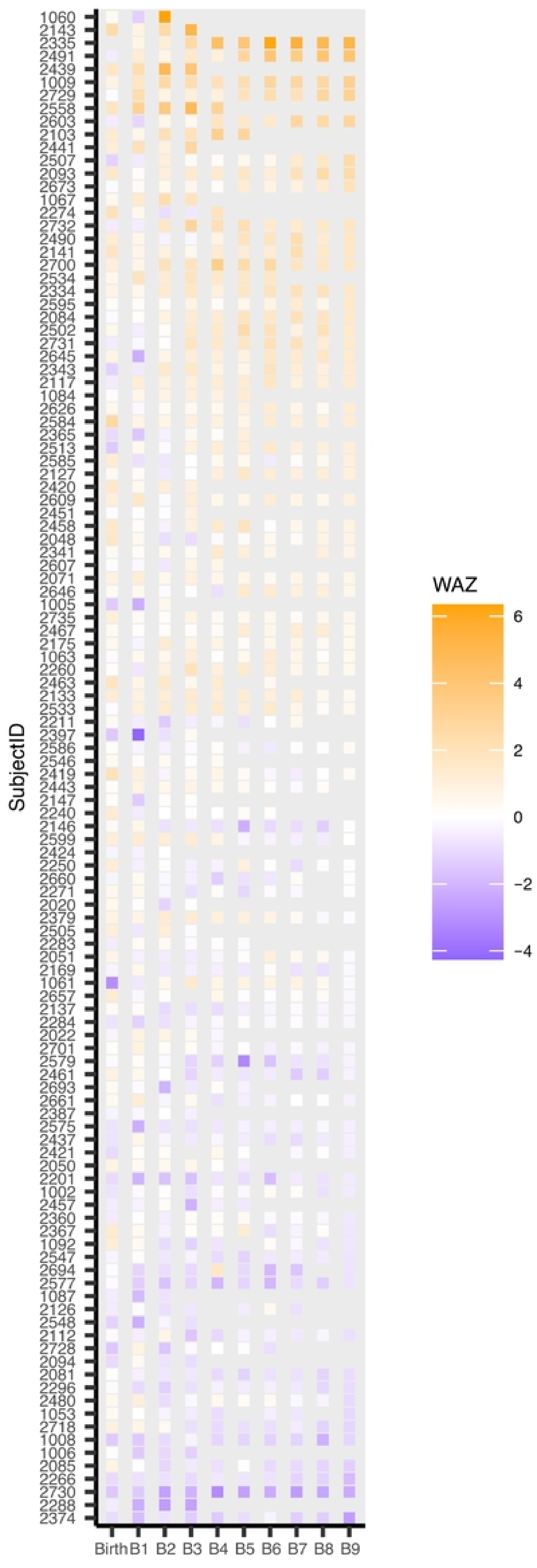
Weight for age Z-scores (WAZ) for each baby, from birth to age 3 years, sorted by WAZ at the last visit. Weights were assessed from the medical record at birth and from household visits starting at approximately age 2 months (B1) then every four months (B2-B8) until the third birthday (B9). WAZ values range from -4 (dark purple) to +6 (dark orange).

**S4 Fig:**
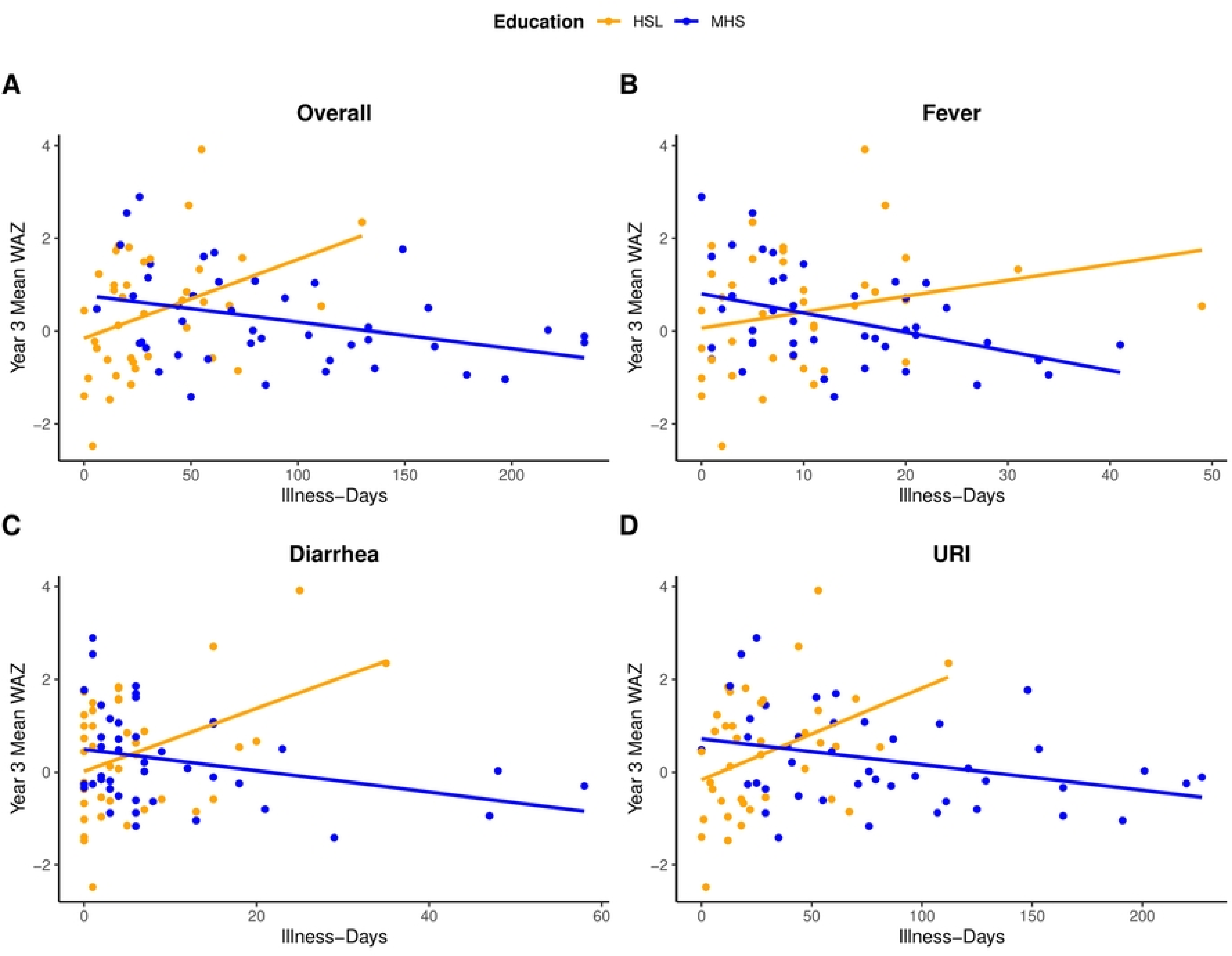
Days of maternally reported infection-like illness in years 1-2 by mean WAZ in year 3 (Year 3 mean WAZ [meanWAZ]), stratified by education level. Illness-days: days of maternally-reported illness in years 1 and 2 combined for (A) illness overall, (B) fever, (C) diarrhea, (D) upper respiratory infection (URI). Year 3 mean WAZ: mean WAZ measured over year 3. Education level: high school or less (HSL)[orange], more than high school (MHS)[blue]. (Simple linear regression; model details in Table 2 and Table S3.)

**S5 Fig:**
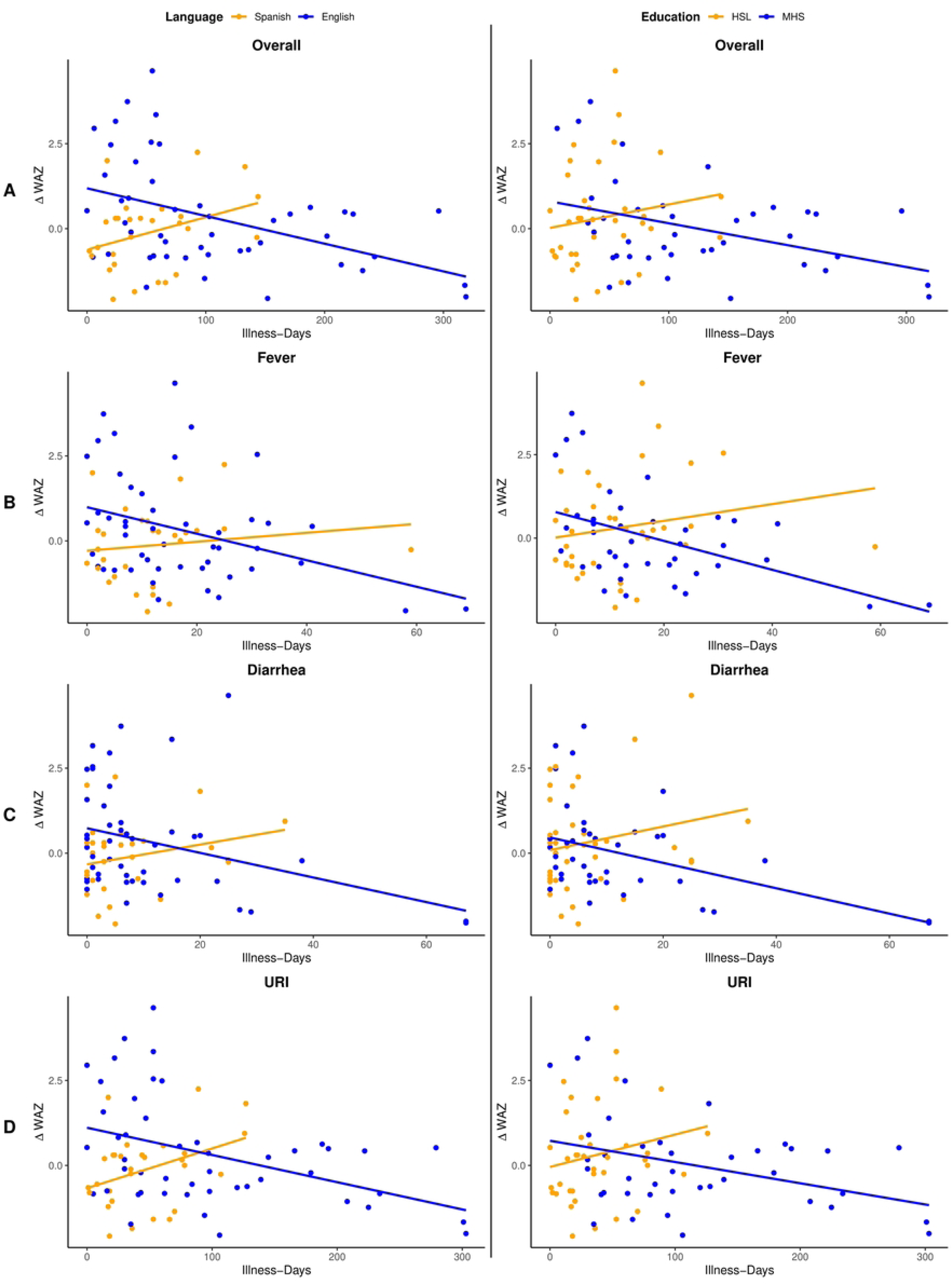
Days of maternally reported infection-like illness in years 1-3 by change in WAZ from birth to third birthday (deltaWAZ), stratified by preferred language and by education level. Days of maternally reported illness in years 1, and 3 combined: (A) illness overall, (B) fever, (C) diarrhea, (D) upper respiratory infection (URI). deltaWAZ (ΔWAZ): change from WAZ at birth to WAZ at the third birthday. Preferred language: English [blue], Spanish [orange]. Education level: high school or less (HSL)[orange], more than high school (MHS)[blue]. Columns: stratified by language, stratified by education level. (Simple linear regression; model details in Table S3.)

**S6 Fig:**
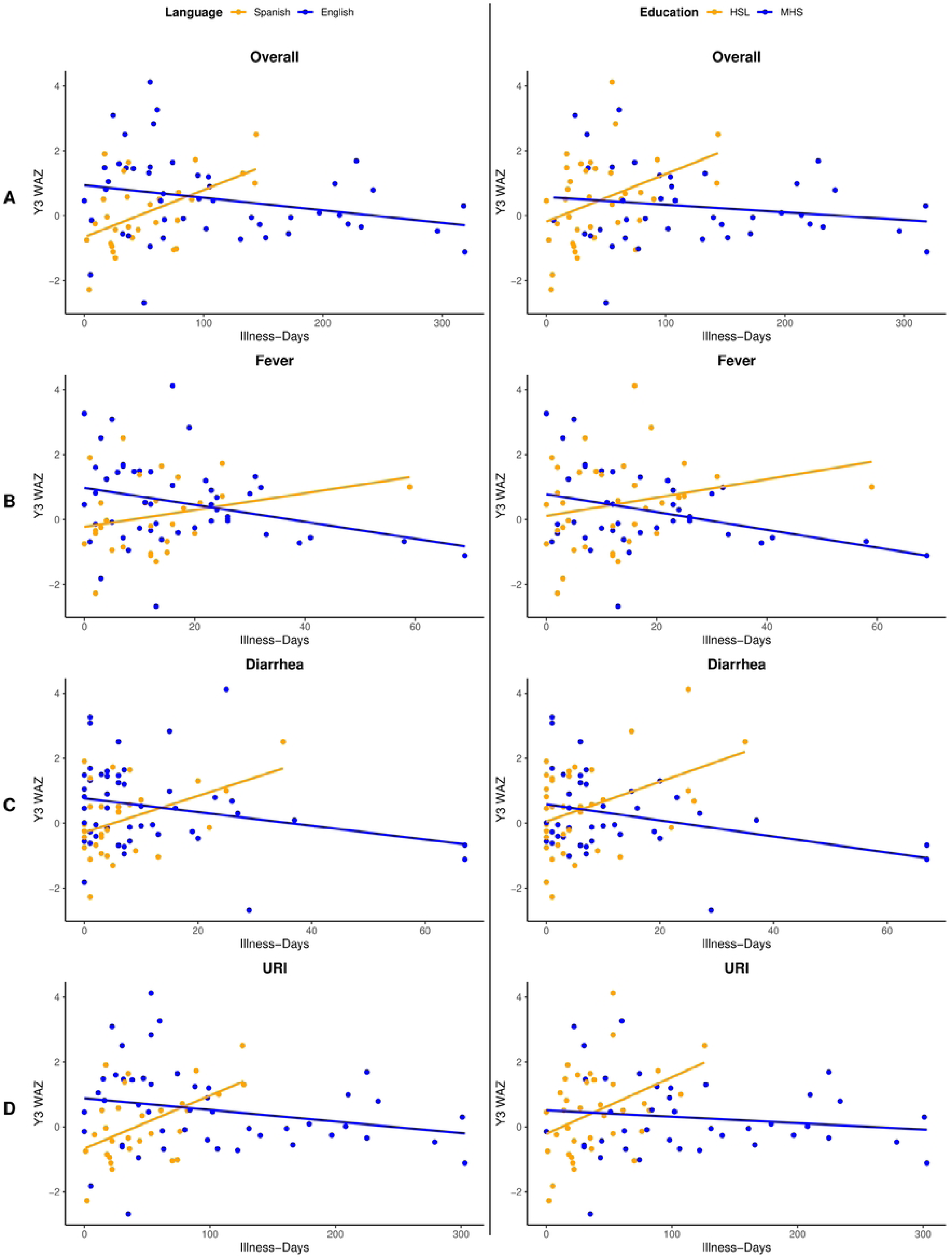
Days of maternally reported infection-like illness in years 1-3 and WAZ at the third birthday (Y3 WAZ) stratified by preferred language and by education level. Days of maternally reported illness in years 1, and 3 combined: (A) illness overall, (B) fever, (C) diarrhea, (D) upper respiratory infection (URI). Y3 WAZ: WAZ at the third birthday. Preferred language: English [blue], Spanish [orange]. Education level: high school or less (HSL)[orange], more than high school (MHS)[blue]. Columns: stratified by language, stratified by education level. (Simple linear regression; model details in Table S3.)

**S7 Fig: Days of maternally reported infection-like illness in year 1 alone and mean WAZ in years 2 and 3 (Years 2-3 mean WAZ) stratified by preferred language and by education level.** Days of maternally reported illness in years in year 1 alone: (A) illness overall, (B) fever, (C) diarrhea, (D) upper respiratory infection (URI). Y2-3 mean WAZ: mean WAZ in years 2 and 3. Preferred language: English [blue], Spanish [orange]. Education level: high school or less (HSL)[orange], more than high school (MHS)[blue]. Columns: stratified by language, stratified by education level. (Simple linear regression; model details in Table S3.)

**S1 Table: Comparison of illness episodes from clinical records and illness days by maternal report, overall and by subtype (fever, diarrhea and URI), overall and stratified by preferred language (English vs. Spanish) or by education level (more than high-school, high-school or less) (N=64)**

**S2 Table: Maternal reports of illness occurring within 14 days of each clinical diagnosis, overall and stratified by preferred language (English, Spanish) or by education level (MHS, HSL) (N=64)**

**S3 Table: Linear models of days of maternally reported illnesses versus the growth measures: mean WAZ in year 3 (meanWAZ); change in WAZ between birth and age 36 months (ΔWAZ); mean WAZ in years 2 and 3 combined (Y23meanWAZ) and WAZ at the third birthday only (Y3WAZ)**

## References

1. World Health Organization. Obesity: preventing and managing the global epidemic. Report of a WHO consultation. World Health Organ Tech Rep Ser. 2000;894:i-xii,1-253.

2. Blüher M. Obesity: global epidemiology and pathogenesis. Nat Rev Endocrinol. 2019;15:288–298.

3. Pedersen MM, Ekstrøm CT, Sørensen TIA. Emergence of the obesity epidemic preceding the presumed obesogenic transformation of the society. Sci Adv. 2023;9:eadg6237.

4. Armstrong GL, Conn LA, Pinner RW. Trends in Infectious Disease Mortality in the United States During the 20th Century. JAMA. 1999;281(1):61–66.

5. Cohen ML. Changing patterns of infectious disease. Nature. 2000;406(6797):762–7.

6. Stern AM, Markel H. International efforts to control infectious diseases, 1851 to the present. JAMA. 2004;292(12):1474-9.

7. Davenport R. Patterns of death, 1800-2020. In: Stearns PN, ed. The Routledge History of Death since 1800. London and New York: Taylor and Francis Group; 2021:21-44.

8. Suzuki TA, Fitzstevens JL, Schmidt VT, Enav H, Huus KE, Mbong Ngwese M, et al. Codiversification of gut microbiota with humans. Science. 2022;377(6612):1328–1332.

9. Evans S, Repasky E, Fisher D. Fever and the thermal regulation of immunity: the immune system feels the heat. Nat Rev Immunol 2015;15:335–349.

10. Landsberg L, Young JB, Leonard WR, Linsenmeier RA, Turek FW. Is obesity associated with lower body temperatures? Core temperature: a forgotten variable in energy balance. Metabolism. 2009;58(6):871–6.

11. Guerrant RL, DeBoer MD, Moore SR, Scharf RJ, Lima AA. The impoverished gut—a triple burden of diarrhoea, stunting and chronic disease. Nat Rev Gastroenterol Hepatol. 2013;10(4):220–9.

12. Richard SA, Black RE, Gilman RH, Guerrant RL, Kang G, Lanata CF, et al. Diarrhea in early childhood: short-term association with weight and long-term association with length. Am J Epidemiol. 2013;178(7):1129–38.

13. Stephensen CB. Burden of infection on growth failure. J Nutr. 1999;129(2):534S–8S.

14. Li DK, Chen H, Ferber J, Odouli R. Infection and antibiotic use in infancy and risk of childhood obesity: a longitudinal birth cohort study. Lancet Diabetes Endocrinol. 2017; 5:18–25.

15. Ohler AM, Braddock A. Infections and antibiotic use in early life, and obesity in early childhood: a mediation analysis. Int J Obes. 2022;46:1608–1614

16. Prins-van Ginkel AC, Wijga AH, Bruijning-Verhagen PCJ, Brunekreef B, Gehring U, van der Hoek W, et al. Early childhood infections and body mass index in adolescence. Int J Obes (Lond). 2021 May;45(5):1143–1151.

17. Ley C, de la Luz Sanchez M, Mathur A, Yang S, Sundaram V, Parsonnet J. Stanford’s Outcomes Research in Kids (STORK): a prospective study of healthy pregnant women and their babies in Northern California. BMJ Open. 2016;6(4):e010810.

18. Harris PA, Taylor R, Thielke R, Payne J, Gonzalez N, Conde JG. Research electronic data capture (REDCap)--a metadata-driven methodology and workflow process for providing translational research informatics support. J Biomed Inform. 2009;42(2):377–381.

19. WHO Weight for age standards. WHO Weight for age standards. https://www-who-int/tools/child-growth-standards/standards/weight-for-age Accessed Mar 11 2015

20. Stanford Digital Registry. 10.25740/wp542hm7459

21. Marin G, Sabogal F, Marin BV, Otero-Sabogal R, Perez-Stable EJ. Development of a short acculturation scale for Hispanics. Hisp J Behav Sci. 1987; 9(*2*):183–205.

22. Richard SA, Black RE, Gilman RH, Guerrant RL, Kang G, Lanata CF, et al. Catch-up growth occurs after diarrhea in early childhood. J Nutr. 2014;144(6):965–71.

23. Grier WR, Kratimenos P, Singh S, Guaghan JP, Koutroulis I. Obesity as a Risk Factor for Urinary Tract Infection in Children. Clin Pediatr. 2016;55(10):952–956.

24. Kao AM, Arnold MR, Prasad T, Schulman AM. The impact of abnormal BMI on surgical complications after pediatric colorectal surgery. J Pediatr Surg. 2019;54(11):2300–2304.

25. Kraft R, Herndon D, Williams F, Al-Mousawi AM, Finnerty CC, Jeschke MG. The effect of obesity on adverse outcomes and metabolism in pediatric burn patients. Int J Obes. 2012;36:485–490.

26. Song WM, Guo J, Xu TT, Li SJ, Liu JY, Tao NN, et al. Association between body mass index and newly diagnosed drug-resistant pulmonary tuberculosis in Shandong, China from 2004 to 2019. BMC Pulm Med. 2021;21(1):399.

27. Wijga AH, Scholtens S, Bemelmans WJ, de Jongste JC, Kerkhof M, Schipper M, et al. Comorbidities of obesity in school children: a cross-sectional study in the PIAMA birth cohort. BMC Public Health. 2010;10:184.

28. Yim HE, Han KD, Kim B, Yoo KH. Impact of early-life weight status on urinary tract infections in children: a nationwide population-based study in Korea. Epidemiol Health. 2021;43:e2021005.

29. Ley C, Willis L, de la Luz Sanchez M, Parsonnet J. Recall accuracy of weekly automated surveys of health care utilization and infectious disease symptoms among infants over the first year of life. PLoS ONE. 2019;14(12):e0226623.

30. Bruijnzeels MA, Van der Wouden JC, Foets M, Prins A, Van Den Heuvel WJ. Validity and accuracy of interview and diary data on children’s medical utilisation in The Netherlands. JECH. 1998;52(1):65–9.

31. Murray KD, El-Mohandes AA, El-Khorazaty MN, Kiely M. Low-income minority mothers’ reports of infant health care utilisation compared with medical records. Paediatr Perinat Epidemiol. 2007;21(3):274–83.

32. Langer S, Klee B, Gottschick C, Mikolajczyk R. Birth cohort studies using symptom diaries for assessing respiratory diseases-a scoping review. PLoS One. 2022;17(2):e0263559.

33. American Academy of Pediatrics. Infant food and feeding. Available at: https://www.aap.org/en/patient-care/healthy-active-living-for-families/infant-food-and-feeding/. Accessed May 12, 2023.

34. Cartagena DC, Ameringer SW, McGrath J, Jallo N, Masho SW, Myers BJ. Factors contributing to infant overfeeding with Hispanic mothers. JOGNN. 2014;43:139–59.

35. Howe TH, Hinojosa J, Sheu CF. Latino-american mothers’ perspectives on feeding their young children: a qualitative study. AJOT. 2019;73:7303205110p1-1.

36. Ertmann RK, Siersma V, Reventlow S, Söderström M. Infants’ symptoms of illness assessed by parents: impact and implications. Scand J Prim Health Care. 2011;29(2):67–74.

37. Zolopa C, Leon M, Rasmussen A. A Systematic Review of Response Styles Among Latinx Populations. Assessment. 2024;31(4):947–962.

38. Glass RI, Lew JF, Gangarosa RE, LeBaron CW, Ho MS. Estimates of morbidity and mortality rates for diarrheal diseases in American children. J Pediatr. 1991;118:S27–33.

39. Wright AL, Taussig LM, Ray CG, Harrison HR, Holberg CJ, Group Health Medical Associates. The Tucson Children’s Respiratory Study: II. Lower respiratory tract illness in the first year of life. Am J Epidemiol. 1989;129(6):1232–46.

40. Hay AD, Anderson E, Ingle S, Beck C, Hollingworth W. Respiratory Tract Infections in Children in the Community: Prospective Online Inception Cohort Study. Ann Fam Med. 2019;17(1):14–22.

41. Mihala G, Grimwood K, Lambert SB, Ware RS. Community-level burden of acute diarrhoeal illness in the first 2 years of life in Brisbane, Australia: A birth cohort study. J Paediatr Child Health. 2021;57(1):140–146.

42. Vissing NH, Chawes BL, Rasmussen MA, Bisgaard H. Epidemiology and Risk Factors of Infection in Early Childhood. Pediatrics. 2018;141(6):e20170933.

43. Sherman JA, Bennett JS, Koranyi K, Kreppel A, Simon R. Common childhood viral infections. Curr Probl Pediatr Adolesc Health Care. 2015;45:21–5.

44. D’Souza-Vazirani D, Minkovitz CS, Strobino DM. Validity of maternal report of acute health care use for children younger than 3 years. Arch Pediatr Adolesc Med. 2005;159(2):167–72.

45. Savilahti R, Uitti J, Husman T. Validity and recall of information from questionnaires concerning respiratory infections among schoolchildren. Cent Eur J Public Health. 2005;13(2):74–7.

46. Lampi J, Ung-Lanki S, Santalahti P, Pekkanen J. Test-retest repeatability of child’s respiratory symptoms and perceived indoor air quality - comparing self- and parent-administered questionnaires. BMC Pulm Med. 2018;18(1):32.

47. Young BE, Johnson SL, Krebs NF. Biological determinants linking infant weight gain and child obesity: current knowledge and future directions. Adv Nutr. 2012;3(5):675–86.

